# Locus-specific genetic overlap between male-pattern baldness, same-sex sexual behaviour and reproductive-fitness traits

**DOI:** 10.64898/2026.12.22.26371313

**Authors:** Chen-Yang Su

## Abstract

Male-pattern baldness (MPB) is heritable and androgen-dependent. A male-specific *TCF12* locus was previously reported to be shared between MPB and same-sex sexual behaviour (SSB), but whether MPB shares a broader genetic basis with SSB or reproductive fitness is unknown. Using European-ancestry GWAS summary statistics, we combined LD-score regression, colocalization (SharePro) and Mendelian randomization (MR). Genome-wide, MPB correlated weakly and nominally with SSB (combined *r*_g_ = 0.076, *P* = 0.04; male SSB *P* = 0.24) but significantly with lower reproductive success (children ever born *r*_g_ = −0.072, *P* = 1.1 × 10^−3^; childlessness *r*_g_ = +0.076, *P* = 2.8 × 10^−3^). At *TCF12*, MPB colocalized with male SSB (SharePro 0.98; the male-SSB lead reaches *P* < 10^−26^ for MPB) but not female SSB (0.001), a sex-specific signal; because colocalization used an external LD reference at a multi-signal locus, confirming a single shared causal variant would require in-sample fine-mapping. MPB also colocalized with reproduction at *ESR1, FADS1/2* and 17q21.31. MR showed no genome-wide MPB→SSB effect but linked MPB-increasing liability to fewer children and greater childlessness. Sex-specific fertility GWAS largely independent of UK Biobank gave no evidence of a female benefit (*r*_g_ = −0.058, *P* = 0.08) and did not clearly replicate a cost in men (*r*_g_ = −0.009, *P* = 0.85). MPB thus shares a focal, sex-specific signal with male SSB and discrete colocalizing reproductive signals, not a pervasive polygenic background. SSB here is a behavioural phenotype, not a measure of sexual orientation or identity, and these population- and locus-level results carry no individual-predictive meaning.

## Introduction

Male-pattern baldness (androgenetic alopecia) is the most common form of hair loss in men, is strongly dependent on androgen signalling, and is among the most heritable of human complex traits. A genome-wide association study (GWAS) of 205,327 men estimated a SNP-based heritability of approximately 0.39 and identified 624 near-independent loci, with a substantial X-chromosome contribution centred on the androgen-receptor (*AR*)/*EDA2R* region^1^. Because MPB is a visible, sexually dimorphic readout of androgen sensitivity, its associated loci can be tested for overlap with other sexually dimorphic and reproduction-related traits.

The GWAS of same-sex sexual behaviour (SSB) by Ganna and colleagues^2^ reported that SSB is highly polygenic, only partially shared between the sexes, and substantially shaped by social and environmental context, with common variants explaining an estimated 8–25% of variation in liability. At one of the two male-specific signals in that study, rs28371400 near *TCF12*, the SSB-associated allele was also associated with greater male-pattern balding, suggesting a link through sex-hormone or sexual-differentiation biology. Whether this is an isolated pleiotropic locus or part of a broader shared genetic basis between MPB and SSB has not been examined.

A second, evolutionary question concerns reproductive fitness. If genetic liability to MPB is correlated with reproductive success^3–5^, the persistence of MPB-increasing alleles could be understood in terms of fitness, either as a cost balanced by pleiotropic benefit, or as a sexually antagonistic trade-off in which alleles deleterious to one sex are advantageous to the other. The original MPB GWAS reported that more severe balding was phenotypically associated with slightly fewer children fathered (*r* = −0.026), inferred a small negative selection gradient (−0.018 per MPB standard deviation), and noted nominal genetic correlations with fewer live births (*r*_g_ = −0.06) and later age at first birth in women^1^. To our knowledge, MPB has not been analysed locus by locus against the larger reproductive-success GWAS published since.

Here we combine genome-wide genetic correlation, locus-level colocalization and Mendelian randomization to test whether MPB shares inherited biology with SSB and with reproductive-fitness traits, and to separate pervasive polygenic overlap from focal, locus-specific sharing. We deliberately frame the SSB analyses in terms of shared regulatory biology of androgen- and sex-hormone–related traits, and emphasise that SSB is a complex, socially contextual behaviour that is not genetically predictable at the individual level^2^. Throughout, “same-sex sexual behaviour” denotes the binary behavioural phenotype of Ganna et al.^2^ (“ever had a same-sex sexual partner”) and is not a measure of sexual orientation or identity; the two should not be equated, and a locus associated with this behaviour does not explain any individual’s orientation.

## Methods

Using publicly available European-ancestry GWAS summary statistics (build GRCh37), we tested for shared inherited biology between male-pattern baldness (MPB), same-sex sexual behaviour (SSB) and reproductive-fitness traits in three layers of increasing resolution: genome-wide genetic correlation, locus-level colocalization, and bidirectional two-sample Mendelian randomization (MR). MPB was the quantitative BOLT-LMM GWAS of Yap et al.^1^ (*N* = 205,327 men; MPB *P*-values quoted throughout are the P_BOLT_LMM mixture-model statistic); SSB was the UK Biobank GWAS of Ganna et al.^2^ (combined, male and female; autosomes only); reproductive-fitness traits were number of children ever born (NEB; *N* = 785,604) and childlessness (UK Biobank only; *N* = 450,082)^3^, and children fathered (men), live births (women) and number of older siblings (Neale Lab UK Biobank round 2). The Neale Lab traits were released as three-category scores rather than raw counts (children fathered 0, 1 or ≥2; live births 0–1, 2 or ≥3; older siblings 0, 1 or ≥2), so their effects are changes in category score. Effects are on the 0/1 probability scale for SSB (linear mixed model), in number of children for NEB, and in log odds for childlessness (logistic model). Provenance, accessions, sample sizes and allele conventions are in Supplementary Table S1; the full procedures are in Supplementary Methods.

The released childlessness effect sizes gave a strongly positive genetic correlation with NEB (*r*_g_ = +0.90, SE 0.01), which is incompatible with the documented coding of 1 = childless, since alleles that raise the number of children should lower childlessness, and is opposite in sign to the −0.90 reported by Mathieson et al. themselves^3^; we therefore re-oriented childlessness (β × −1) so that positive denotes more childless, after which the NEB correlation became −0.90. The released sign was inconsistent with NEB at all 29 genome-wide significant NEB lead variants (> 1 Mb apart), and the re-orientation was corroborated by the independently processed Neale children-fathered GWAS (a different allele convention), which was sign-concordant with NEB at all 26 of those variants present in that GWAS and gives the same MPB direction. The per-locus directions and the genome-wide correlation before and after re-orientation are shown in Supplementary Table S6 and Supplementary Figure S1. As an internal control, the male-specific SSB locus rs28371400 (near *TCF12*) showed the same (T) allele associated with higher MPB and higher male SSB, reproducing Ganna et al.^2^

Genome-wide genetic correlations and SNP-heritabilities were estimated by cross-trait LD-score regression^6,7^ (GenomicSEM^8^; European HapMap3 LD scores), with significance at a Bonferroni threshold over the eight MPB-centric tests. Colocalization used SharePro^9^, a multi-signal method; a locus–trait pair was colocalized when its maximum SharePro probability (share) was ≥ 0.8, with the between-trait lead-variant LD (r^2^, 1000 Genomes EUR^10^) reported as a descriptor of signal proximity. Two-sample MR (TwoSampleMR^11^) used genome-wide significant, LD-independent exposure instruments, with inverse-variance weighting as the primary estimator and MR-Egger, weighted-median, weighted-mode and simple-mode as sensitivity analyses (palindromes removed, as MPB reports minor-allele frequency). Because MPB, SSB and the UK Biobank fitness GWAS that include men share participants, these MR estimates are biased toward the confounded observational association and are interpreted as directional support; the sex-specific NEB GWAS of Barban et al.^4^ (women *N* = 225,230; men *N* = 103,909; effects in standard-deviation units) come predominantly from cohorts outside the UK Biobank and provided a reproductive MR largely free of UK Biobank participants. Analyses used GenomicSEM, TwoSampleMR, SharePro, plink v1.9^12^ and R 4.5.2; analysis code is available from the corresponding author on request.

## Results

We analysed European-ancestry GWAS summary statistics for MPB (*N* = 205,327 men)^1^, SSB (combined, male and female; UK Biobank)^2^, and five reproductive-fitness traits: number of children ever born (NEB) and childlessness^3^, number of children fathered (men) and live births (women), and number of older siblings (Supplementary Table S1; Figure 1). As an orientation control we confirmed that at rs28371400 (near *TCF12*) the same (T) allele was associated with both greater MPB (β = +0.041, *P* = 2.3 × 10^−27^) and greater male SSB (β = +0.0049, *P* = 8.1 × 10^−9^), reproducing the relationship reported by Ganna et al.^2^

**Figure 1.**
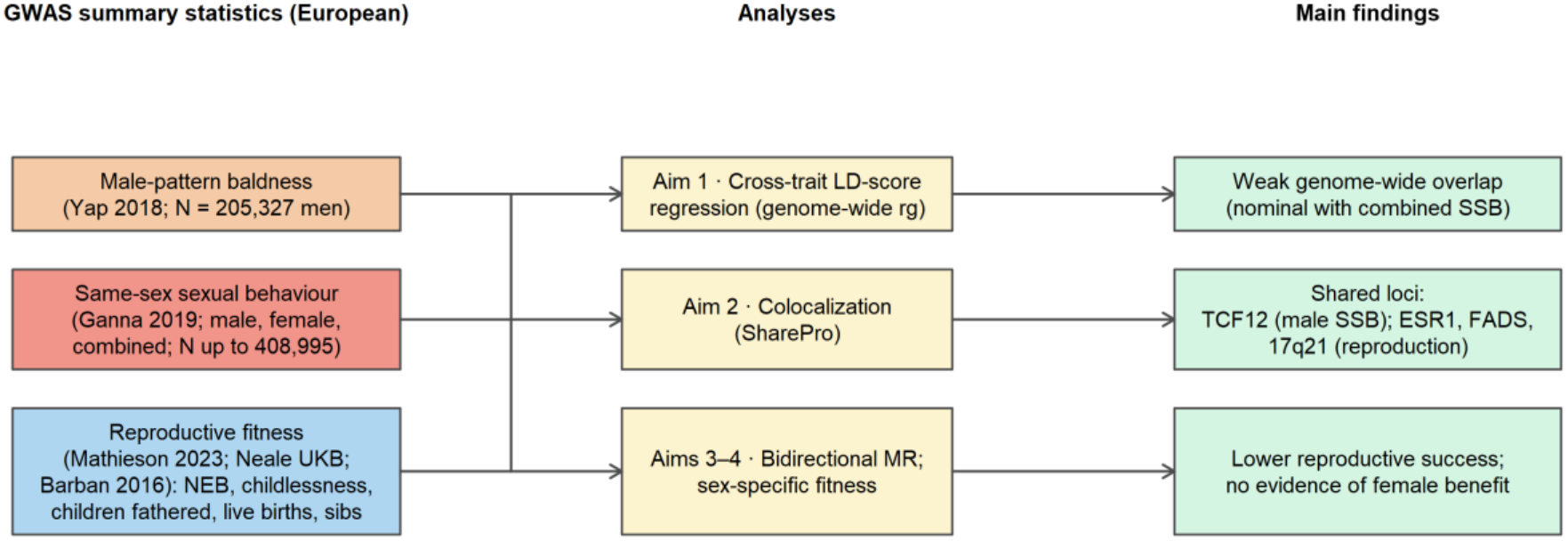
Study overview. European-ancestry GWAS summary statistics for male-pattern baldness (MPB), same-sex sexual behaviour (SSB; male, female and combined) and five reproductive-fitness traits were analysed with cross-trait LD-score regression (genome-wide genetic correlation), SharePro colocalization (locus-level shared signals) and bidirectional Mendelian randomization (including a sex-specific fitness analysis). The right-hand column summarises the main finding from each analysis.

### Weak genome-wide correlation with same-sex behaviour but a significant fitness correlation

By cross-trait LD-score regression, the observed-scale autosomal SNP-heritability of MPB was 0.27 (SE 0.02), with an LD-score intercept of 1.24 and an attenuation ratio of 0.18 (λ_GC_ = 1.49). The elevated intercept indicates a modest residual-confounding or population-structure component in the MPB GWAS that bounds the absolute heritability estimate; because *r*_g_ is normalised by the trait-specific heritabilities and the cross-trait intercept absorbs shared confounding, this does not propagate into the genetic correlations below. This is lower than the 0.39 reported by Yap et al.^1^, as expected: their estimate used GREML, which captures more heritability than LD-score regression, and included the X chromosome, whereas ours is restricted to autosomal HapMap3 variants (their autosomal estimate was 0.36, an LDSC/GREML ratio of 0.76). This affects the absolute h^2^ more than *r*_g_, which is normalised by the trait-specific heritabilities. MPB showed weak, positive genetic correlations with SSB that reached nominal significance only for the combined phenotype (*r*_g_ = 0.076, *P* = 0.043; male *r*_g_ = 0.057, *P* = 0.24; female *r*_g_ = 0.083, *P* = 0.09; Figure 2, Supplementary Table S2). In contrast, MPB was significantly genetically correlated with reproductive success in the direction of *lower* fitness: negatively with NEB (*r*_g_ = −0.072, *P* = 1.1 × 10^−3^) and number of children fathered in men (*r*_g_ = −0.077, *P* = 0.024), and positively with childlessness (*r*_g_ = +0.076, *P* = 2.8 × 10^−3^); the correlations with NEB and childlessness survived Bonferroni correction for the eight MPB-centric tests (*P* < 6.25 × 10^−3^ = 0.05/8). The cross-trait LD-score intercepts for all of these MPB comparisons were close to zero (range −0.019 to +0.021), so the genetic correlations are not inflated by the UK Biobank participants shared between MPB and the partner GWAS. Genetic correlations with live births in women (*r*_g_ = −0.023, *P* = 0.39) and number of older siblings (*r*_g_ = −0.058, *P* = 0.59) were not significant; number of older siblings had no detectable SNP-heritability in this panel (h^2^ = 0.004, SE 0.005), so its genetic correlation is uninterpretable rather than an informative null. The genetic covariance corresponded to only 1–3% of MPB’s additive genetic variance being linearly shared with any single trait (Supplementary Table S2), indicating that genome-wide overlap is modest and focal rather than pervasive.

**Figure 2.**
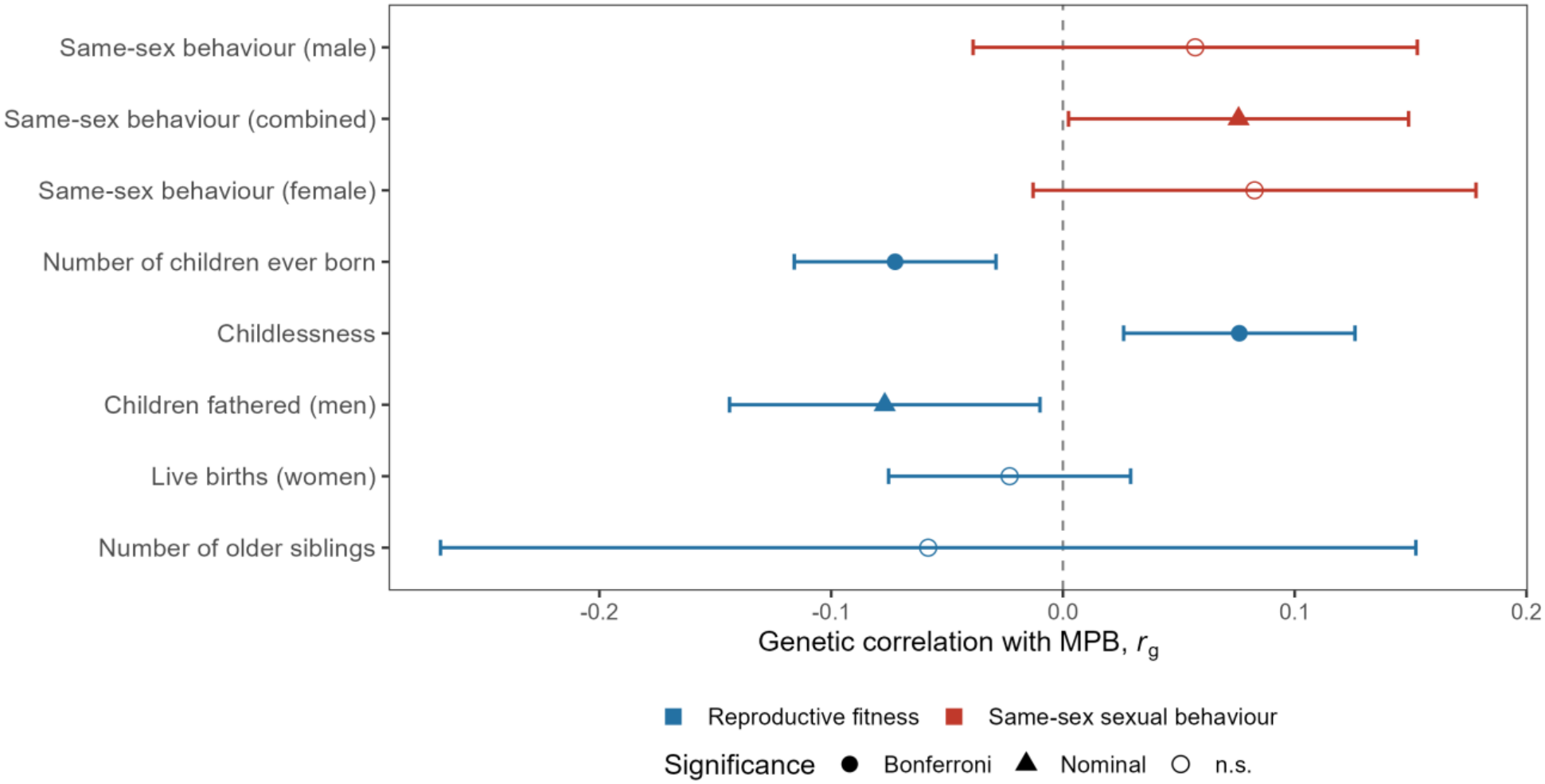
Genome-wide genetic correlations with MPB. Genetic correlations (*r*_g_ ± 95% CI) between MPB and same-sex sexual behaviour (red) and reproductive-fitness traits (blue), estimated by cross-trait LD-score regression. Filled circles, significant after Bonferroni correction (*P* < 6.25 × 10^−3^ = 0.05/8); triangles, nominally significant (*P* < 0.05); open circles, non-significant. Childlessness was sign-aligned so that positive values denote increased childlessness.

### Focal, sex-specific colocalization between MPB and male same-sex behaviour at *TCF12*

To localise the shared signal, we performed colocalization (SharePro) at the *TCF12* locus (tested against male, female and combined SSB) and at additional shared-signal locus–trait pairs where MPB and a partner trait both showed association, giving 19 unique MPB–partner colocalization tests in total (a 20th test, the genome-wide-significant male-SSB lead rs2414487, coincides with the *TCF12* locus and is folded into it). SharePro defined a credible set for 16 of the 19 tests; the three exceptions are childlessness loci where the partner signal was too diffuse to form an effect group at 0.95 coverage, and they are reported as non-colocalized (Supplementary Table S3). At *TCF12* (chr15:57.2 Mb), SharePro colocalized MPB with male SSB (probability 0.978; 22-variant shared credible set) but not with female SSB (0.001), with the combined phenotype intermediate (0.346). The male-SSB lead variant (rs2414487, r^2^ = 0.97 with the previously reported rs28371400) is strongly associated with MPB (*P* = 6.6 × 10^−27^) and lies in moderate LD with the MPB lead (r^2^ = 0.63). Because this colocalization rests on a single method applied with an external 1000 Genomes LD reference at a locus where MPB carries multiple signals, SharePro supports a shared signal but resolving whether the two traits share a single causal variant would require in-sample LD and joint fine-mapping. MPB and male SSB nonetheless show a consistent, sex-specific co-occurrence of strong associations at *TCF12* that persists despite the near-null genome-wide correlation, in contrast to the absence of any signal for female SSB. This extends Ganna et al.^2^, who reported the male-specific SSB association and the shared allele but did not test colocalization (Figure 3a).

**Figure 3.**
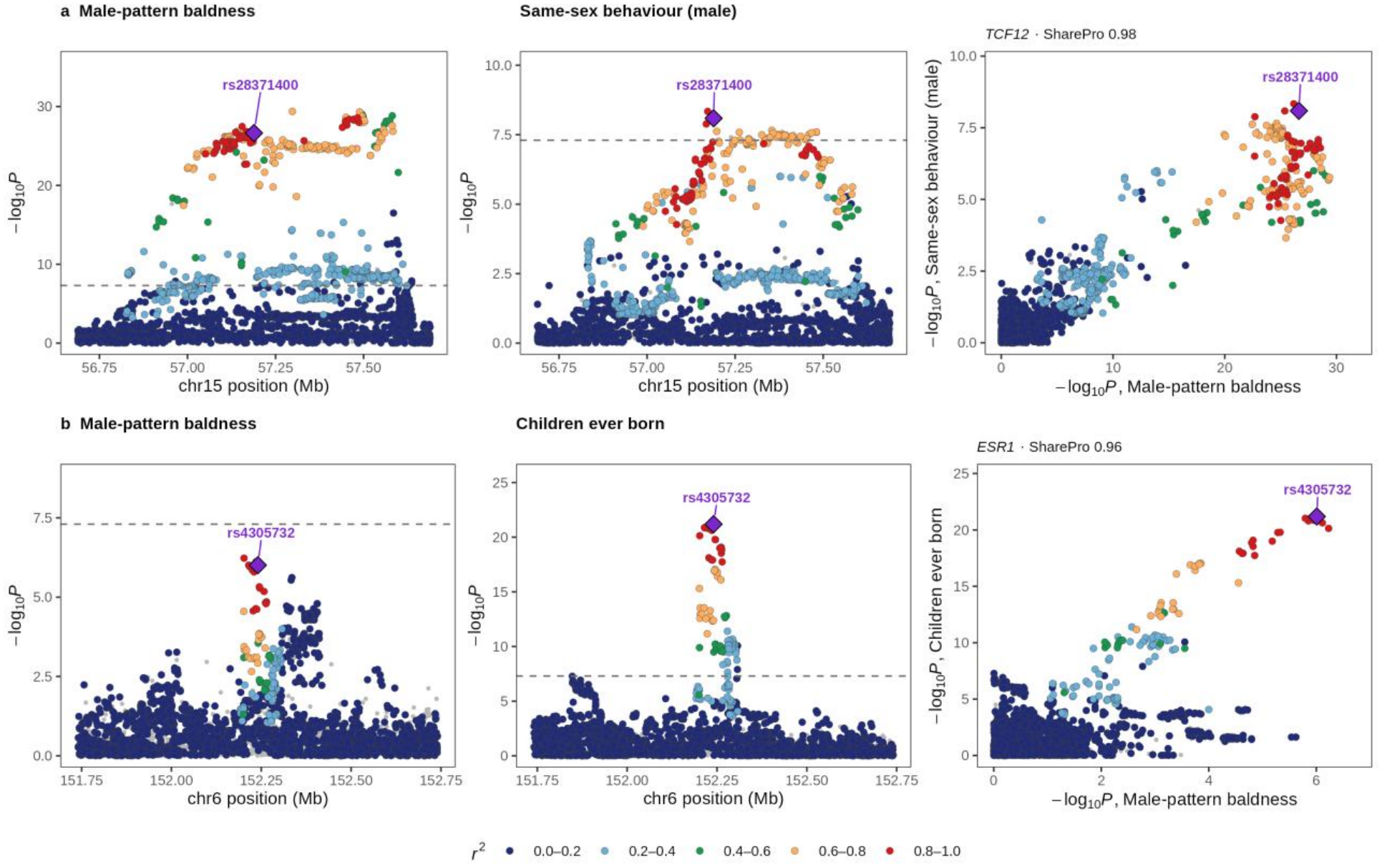
Locus-level colocalization. Regional association (−log_10_*P* versus position; ±500 kb windows) and locuscompare scatter plots for (a) the *TCF12* locus (MPB versus male SSB) and (b) the *ESR1* locus (MPB versus number of children ever born). In every panel variants are coloured by linkage disequilibrium (*r*^2^; 1000 Genomes EUR) with the reference variant each window was defined around, drawn as a labelled purple diamond (rs28371400 at *TCF12*, rs4305732 at *ESR1*); grey points lack reference LD. The dashed line marks genome-wide significance (*P* = 5 × 10^−8^). Scatter subtitles give the SharePro colocalization probability (*ESR1*, b: 0.96; *TCF12*, a: 0.978). Both windows used an external 1000 Genomes LD reference; at *TCF12*, where MPB carries multiple signals, this supports but does not resolve a single shared causal variant (Supplementary Table S3).

### MPB colocalizes with reproductive-fitness traits at *ESR1, FADS1/2* and 17q21.31

Across reproductive-fitness traits, SharePro colocalized MPB with 10 further locus–trait pairs (Supplementary Table S3). Seven map to three regions and had the two traits’ lead variants in high LD (r^2^ ≥ 0.6): *ESR1* (estrogen receptor 1; chr6:152 Mb) colocalized with NEB (SharePro 0.960) and childlessness (0.942; Figure 3b); *FADS1/2* (chr11:61.5 Mb), reported to be under ongoing natural selection on reproduction^3^, colocalized with NEB (0.997) and live births (0.986); and 17q21.31 colocalized with live births (0.975), NEB (1.00) and childlessness (0.998). The partner traits’ lead variants were strongly associated with MPB at 17q21.31 (|*Z*| = 24–29) and genome-wide significant at *FADS1/2* (|*Z*| = 8.7). The remaining three colocalized pairs had lead variants in low between-trait LD (r^2^ ≤ 0.32) and are interpreted cautiously: two on chromosomes 1 and 16 (both NEB), plus a secondary *ESR1* signal on chromosome 6 for live births (SharePro 0.925, lead-variant r^2^ = 0). At *ESR1* the MPB association was suggestive rather than genome-wide significant (minimum *P* = 5.9 × 10^−7^), yet colocalized across reproductive phenotypes.

Gene labels here denote the nearest plausible candidate at each region and are not anchored to expression data; the lead variants were not tested for eQTL colocalization, and two of the regions (*FADS1/2* and the 17q21.31 inversion) are among the most pleiotropic in the genome, where colocalization between well-powered traits is common and does not by itself imply a sex-hormone-specific mechanism.

### Mendelian randomization does not support a pervasive MPB–SSB relationship, but points to lower reproductive success

From 378 LD-independent, genome-wide significant MPB instruments (mean *F* = 110), of which up to 327 remained per outcome after harmonization (per-outcome counts in Supplementary Table S4), two-sample Mendelian randomization gave no evidence for an effect of genetically predicted MPB on male SSB (β = −0.0005, *P* = 0.65) or combined SSB (β = −0.0001, *P* = 0.83) (Supplementary Table S4), consistent with the near-null genome-wide genetic correlation and indicating that the MPB–SSB relationship is confined to specific loci rather than acting through the polygenic background. The reverse direction, treating SSB as the exposure and MPB as the outcome, rested on only one or two instruments and was uninformative.

For reproductive fitness, each unit of genetically predicted MPB score was associated with fewer children ever born (β = −0.023 children, *P* = 2.5 × 10^−6^), a lower children-fathered category in men (β = −0.021, *P* = 4.1 × 10^−5^) and greater childlessness (β = +0.055 log odds, *P* = 3.7 × 10^−7^; odds ratio 1.056, 95% CI 1.034–1.079); these estimates were directionally consistent across inverse-variance-weighted, weighted-median and MR-Egger estimators (Figure 4, Supplementary Table S4). Between-instrument heterogeneity was present for NEB, childlessness and live births (Cochran’s *Q P* < 10^−5^), as expected for a highly polygenic exposure, but not for children fathered (*P* = 0.12) or older siblings (*P* = 0.16), and the MR-Egger intercept gave no evidence of directional pleiotropy for any reproductive outcome (all *P* > 0.2). The association with live births in women was significant by IVW (β = −0.017, *P* = 9.3 × 10^−4^) but not consistent across estimators (weighted-median *P* = 0.29), and there was no association with number of older siblings. We emphasise that MPB, SSB and the UK Biobank fitness GWAS share participants wherever the outcome GWAS includes men; with such overlap two-sample MR is biased toward the confounded observational association, so these estimates are not an independent line of evidence from the genetic correlations above but a directional readout of largely the same within-UK-Biobank genetic covariance, and weak-instrument bias points the same way. The live-births GWAS includes only women and so shares no participants with the male-only MPB GWAS, but it comes from the same cohort. The analysis against the predominantly non-UK-Biobank Barban GWAS is presented next and is the cleaner causal test, albeit a less well-powered one.

**Figure 4.**
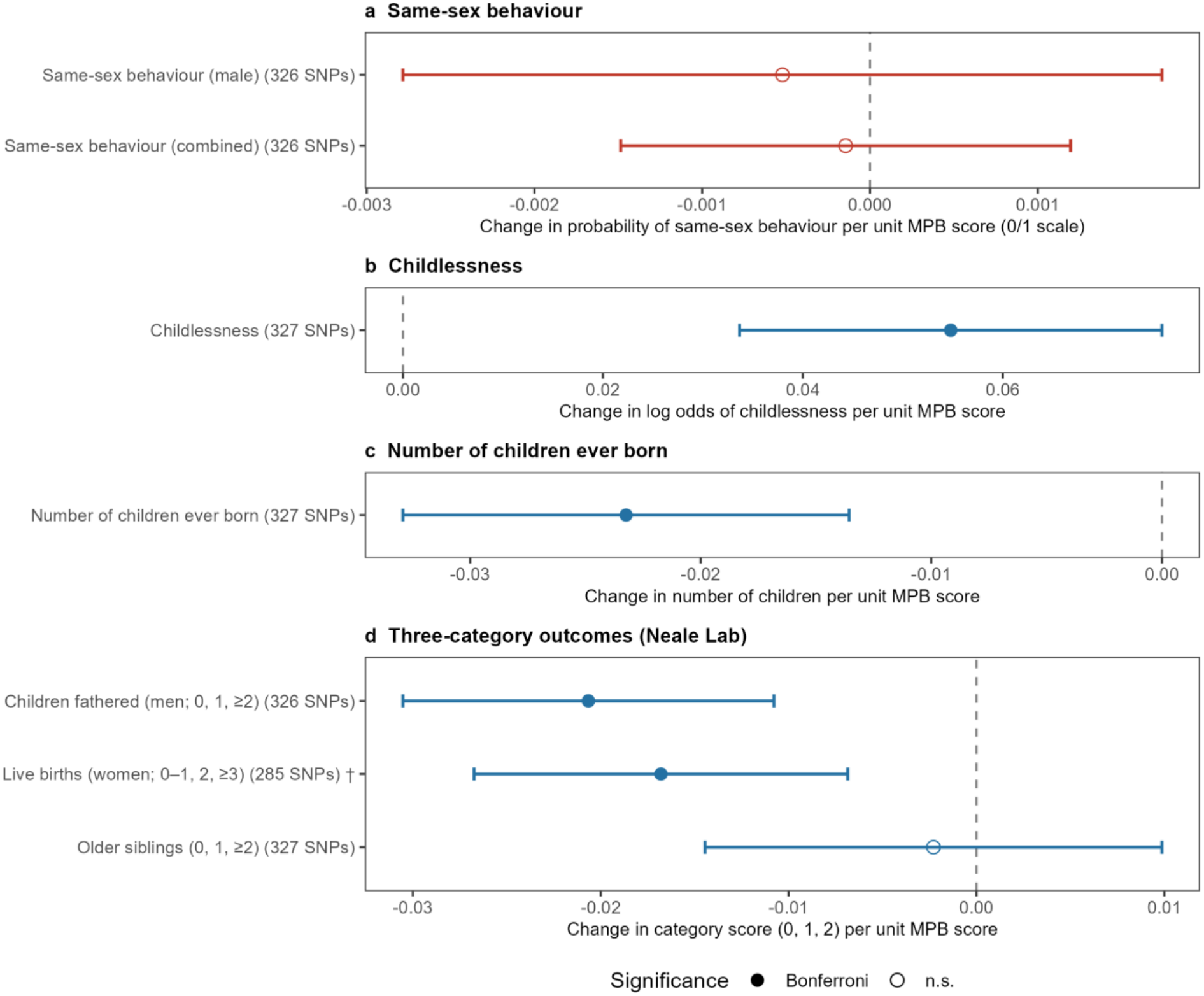
Mendelian randomization of MPB on sexual behaviour and reproductive fitness. Inverse-variance-weighted estimates of the effect of genetically predicted MPB (± 95% CI), with the number of instruments shown per outcome. Panels use different outcome scales and are not directly comparable: (a) same-sex behaviour, change in probability (0/1 scale); (b) childlessness, change in log odds; (c) number of children ever born, change in number of children; (d) Neale Lab outcomes released as three-category scores (categories in parentheses), change in category score. All effects are per unit of MPB score. Filled circles, significant after Bonferroni correction; open circles, non-significant. Red, same-sex behaviour; blue, reproductive fitness. †The live-births estimate was significant by IVW but not consistent across estimators (weighted-median *P* = 0.29; Supplementary Table S4).

### No evidence of a female reproductive benefit in data largely independent of UK Biobank

A sexually antagonistic model would predict that MPB-increasing alleles raise reproductive success in women even as they reduce it (or are neutral) in men. We tested this using number of children ever born in women from Barban et al.^4^ (*N* = 225,230), which is both larger and a more complete fertility measure than the three-category UK Biobank live-births GWAS and, because the Barban cohorts are predominantly outside the UK Biobank, is less exposed to UK-Biobank-specific confounding. Mathieson et al.^3^ analysed a larger sample of women (*N* = 478,624), but the summary statistics we obtained from that study were sex-combined. The genetic correlation of MPB with female NEB was negative, not positive (*r*_g_ = −0.058, *P* = 0.077), and Mendelian randomization was negative across all five estimators (IVW β = −0.013, *P* = 0.10; MR-Egger β = −0.031, *P* = 0.05; weighted median β = −0.011, *P* = 0.37), though none reached significance. In men the genetic correlation was null (*r*_g_ = −0.009, *P* = 0.85). The IVW estimate in men was a nominal cost (β = −0.027, *P* = 0.021) but was not consistent across estimators; MR-Egger reversed sign (β = +0.004, *P* = 0.88) and the weighted median was null (β = −0.012, *P* = 0.52). The MR-Egger intercept test in men gave no positive evidence of directional pleiotropy (intercept *P* = 0.13) and between-instrument heterogeneity was not significant (Cochran’s *Q P* = 0.21), so the instability most likely reflects limited power, since only 155 of 378 genome-wide MPB instruments were present in the HapMap3-based Barban panel, rather than demonstrable pleiotropy. Either way the male Barban estimate is suggestive at most. The firmest conclusion is therefore the lack of evidence for a female benefit, rather than a demonstrated male cost: in these female data the point estimate is negative, the opposite of what a sexually antagonistic model requires. These Barban analyses are nonetheless low-powered (mean χ^2^ ≈ 1.04–1.07), so they constrain the female-benefit hypothesis more than they establish a male cost. Because the Barban cohorts are predominantly outside the UK Biobank, the negative direction in women is unlikely to be purely a UK-Biobank-specific artefact (Supplementary Table S5). The genetic correlation between the Barban and Mathieson NEB GWAS was essentially unity (*r*_g_ ≈ 1.0), which confirms allele orientation and phenotype comparability; it is not independent replication, because the cross-trait intercepts (0.26) indicate that the two GWAS share many participants. We further note that completed fertility in these cohorts is socially and demographically confounded, since educational attainment and age at first birth shape family size and MPB has a nominal genetic correlation with later first birth in women^1^, and that population GWAS of fertility overestimate direct genetic effects; within-sibship analyses attenuate number-of-children estimates relative to population estimates^5^, so the true direct effect is likely smaller than reported here. A within-sibship re-estimation, and a test of whether the MPB–fertility correlation attenuates conditional on educational attainment, would require the controlled within-family consortium data and are the appropriate next steps.

### The androgen-receptor X-chromosome locus is MPB-specific

The strongest MPB signal genome-wide, at the *AR*/*EDA2R* region on the X chromosome (chrX:66.4 Mb; *P* < 10^−2000^), showed no genome-wide significant association with reproductive traits (best NEB *P* ≈ 8 × 10^−5^) and could not be tested against SSB, which lacks X-chromosome coverage. The major androgen-receptor determinant of MPB therefore does not appear pleiotropic for reproductive fitness, unlike the autosomal loci above.

## Discussion

Across genome-wide genetic correlation, colocalization and Mendelian randomization, male-pattern baldness shares a few discrete genetic signals with same-sex sexual behaviour and with reproductive fitness, against only weak genome-wide overlap. We draw three conclusions. First, at *TCF12* MPB and male (but not female) same-sex behaviour share an associated signal despite a near-null genome-wide correlation and no MR effect; SharePro colocalizes them, but because this rests on a single method with an external LD reference at a multi-signal locus, it is best stated as a sex-specific co-occurrence of strong associations pending in-sample fine-mapping rather than a resolved shared variant. Second, the strongest locus-level overlaps were with reproductive-fitness traits; SharePro colocalized MPB with NEB, childlessness or live births at the estrogen receptor *ESR1*, at *FADS1/2* and at 17q21.31, at lead variants in high mutual LD. Third, and most firmly on the evolutionary question, there is no sign of the female reproductive benefit a sexually antagonistic model requires; MPB-increasing liability is instead associated with modestly *reduced* reproductive success (fewer children and greater childlessness) in these cohorts, though the male-specific cost is less secure once sample overlap and demographic confounding are accounted for.

Several of the shared signals lie near genes with sex-hormone relevance, although the gene assignments are positional rather than expression-anchored and should be read as candidate annotations. *ESR1* is the canonical estrogen receptor; *TCF12* is a broadly expressed basic helix–loop–helix transcription factor that Ganna et al. linked to sexual differentiation through its partner *TCF21* and its role downstream of *SRY*^2^, but whose role in these phenotypes has not been shown experimentally; and *FADS1/2* and the 17q21.31 inversion are pleiotropic regions not specific to sex-hormone biology. MPB itself is governed by androgen sensitivity, yet its strongest determinant, the *AR*/*EDA2R* locus, is precisely the one that did not overlap with reproduction (and could not be tested against SSB for lack of X-chromosome coverage), so these results are not a clean convergence on a single androgen–estrogen axis. What they do show is pleiotropy at a handful of specific loci rather than one trait causing another. Establishing that these signals act through *ESR1, TCF12* or sex-hormone pathways specifically would require eQTL colocalization in androgen- or estrogen-responsive tissues, which we did not perform.

Our reproductive-fitness results bear on the evolutionary question of why MPB-increasing alleles persist. A sexually antagonistic balancing-selection model would predict that these alleles raise reproductive success in women. We found no evidence of such a female advantage; in a GWAS of number of children ever born in 225,230 women^4^ the genetic correlation and all five MR estimators were negative, not positive, although none was individually significant. This agrees with Yap et al.^1^, who noted nominal genetic correlations of MPB with fewer live births and later first birth, and is the firmest of our evolutionary conclusions. The complementary claim that MPB-increasing liability lowers *male* reproductive success is weaker: it is significant in the UK Biobank analyses, but those share participants with MPB and are biased toward the observational association, and in the Barban data, which are largely free of UK Biobank participants, the male genetic correlation was null and the MR estimate was significant only by IVW and reversed sign under MR-Egger. The direction is nonetheless consistent across the UK Biobank-based analyses (fewer children, more childlessness) and echoes the phenotypic observation of slightly fewer children fathered among severely bald men, and the small negative selection gradient inferred from it^1^. We are cautious about reading this as Darwinian fitness. Completed family size in these mid-20th-century cohorts is heavily shaped by social, educational and demographic factors, the effect sizes are very small (genetic correlations of about 0.07 in magnitude; MR effects of order 10^−2^ per unit MPB score), and the direct, within-family effect is expected to be smaller still^5^. MPB colocalized with reproduction at *FADS1/2*, a locus reported to be under ongoing natural selection^3^, but this reflects that locus’s broad pleiotropy and does not itself place MPB under selection. If MPB-increasing alleles carry any fitness cost it is slight; their high population frequency is consistent with weak selection and with MPB’s onset around or after peak reproduction, though onset within the reproductive window in many men means a genuine cost would not necessarily be hidden from selection.

Several limitations qualify these conclusions. First, MPB, SSB and the UK Biobank reproductive GWAS draw on overlapping UK Biobank participants, except where the outcome was measured only in women. Cross-trait LD-score regression is robust to sample overlap because the genetic-covariance intercept absorbs it, and colocalization concerns shared causal variants rather than causal effects; but two-sample MR with overlapping samples is biased toward the confounded observational estimate, so our MR results are presented as directional support rather than causal proof. Second, SSB summary statistics were available only for the UK Biobank sub-sample and only for autosomes, precluding analysis of the X chromosome (and of MPB’s dominant *AR*/*EDA2R* signal against SSB) and of the full Ganna meta-analysis. This SSB GWAS is correspondingly less powered, widening every SSB genetic-correlation interval, so the conclusion that MPB–SSB sharing is focal rather than pervasive is power-limited on the SSB side. Third, SSB is a complex behaviour strongly shaped by social and historical context and is not predictable from genotype at the individual level^2^; our analyses concern shared inherited biology at the level of populations and loci, and should not be interpreted as identifying a genetic basis for, or as enabling prediction of, individual sexual orientation. Fourth, reproductive behaviour is socially and demographically confounded, and population GWAS of fertility can overestimate direct genetic effects relative to within-family designs^5^; our fitness correlations should be read in that light. In addition, the Neale Lab fertility traits were available only as three-category scores with different cut points in men and women, and the live-births score places women with no children and women with one child in the same category, so these estimates cannot be compared directly between the sexes. Fifth, all colocalization was performed with a single method (SharePro) and an external 1000 Genomes LD reference rather than in-sample LD. At *TCF12*, where MPB carries several signals, this supports but does not resolve a shared causal variant, and reference-LD misspecification is most acute across the 17q21.31 inversion. We therefore report the SharePro probability alongside the between-trait lead-variant LD, treat colocalized pairs whose lead variants are in low mutual LD (r^2^ < 0.6) as more tentative, and note that confirming any of these signals would require in-sample LD with joint fine-mapping and eQTL colocalization to anchor the gene assignments. Finally, all analyses were restricted to European-ancestry data and to common variants.

Combining genome-wide and locus-level methods answered a question that neither resolves alone. MPB and these behavioural and reproductive traits do not share a pervasive polygenic background; they share a handful of specific loci. Reading “shared genetic architecture” locus by locus, rather than as one genome-wide number, separates the focal *TCF12* signal from the weak diffuse overlap and from the small reproductive cost suggested by the UK Biobank-based analyses, three relationships that a single genetic correlation would have blurred into one.

## Data Availability

All data used in the present study are publicly available GWAS summary statistics: male-pattern baldness at https://cnsgenomics.com/data/mpb; same-sex sexual behaviour in the GWAS Catalog (GCST008649, GCST008650 and GCST008651); number of children ever born and childlessness at https://doi.org/10.17863/CAM.88397; sex-specific number of children ever born in the GWAS Catalog (GCST006046 and GCST006047); and number of children fathered, live births and older siblings at http://www.nealelab.is/uk-biobank. All data produced in the present work are contained in the manuscript and its supplementary material. Analysis code is available from the corresponding author on request.

## Declarations

### Ethics approval and consent to participate

This study used only publicly available, de-identified, summary-level data and required no additional ethical approval; re-use of each dataset is consistent with the originating studies’ public-release terms.

### Responsible interpretation

Because the traits analysed here are socially sensitive, we state explicitly how the findings should and should not be read. First, “same-sex sexual behaviour” is the binary behavioural phenotype of Ganna et al.^2^ (“ever had a same-sex sexual partner”) and is not a measure of sexual orientation or identity; our results do not identify a genetic basis for sexual orientation and have no individual-predictive value; SSB is highly polygenic and strongly shaped by social and historical context, and no genotype predicts an individual’s behaviour or identity. Second, the colocalization at *TCF12* is a single, not-fully-resolved shared signal against an otherwise near-null genome-wide background and should not be described as a “gene for” same-sex behaviour. Third, “reproductive success” and “fitness” are used here in their technical population-genetic sense (counts of children in particular twentieth-century cohorts) and carry no implication about the value, health or worth of any person, behaviour or group; the fitness analyses concern MPB, and nothing here frames same-sex sexual behaviour as a fitness deficit. Fourth, these findings must not be used to support genetic prediction of, selection on, or stigmatisation of any of these traits. We align our interpretation and communication with the approach established by Ganna et al.^2^ for the genetics of sexual behaviour, including their community-engagement and lay-summary materials. All analyses were restricted to European-ancestry data and do not generalise across populations.

### Consent for publication

Not applicable.

## Acknowledgments

C.-Y.S. thanks the participants and investigators of the original studies (Yap et al., Ganna et al., Mathieson et al., Barban et al. and the Neale Lab) for making their GWAS summary statistics publicly available.

## Use of artificial intelligence

Claude (Anthropic) and ChatGPT (OpenAI) were used during this work to assist manuscript preparation.

## Data and Code availability

All GWAS summary statistics are publicly available: MPB (https://cnsgenomics.com/data/mpb); SSB (NHGRI-EBI GWAS Catalog GCST008649–GCST008651); number of children ever born and childlessness from Mathieson et al. (https://doi.org/10.17863/CAM.88397); sex-specific number of children ever born from Barban et al. (GWAS Catalog GCST006046 and GCST006047); and Neale Lab UK Biobank round-2 GWAS of number of children fathered, live births and older siblings (http://www.nealelab.is/uk-biobank). Accessions, URLs and sample sizes are listed in Supplementary Table S1. Analysis code (data preparation, LD-score regression, SharePro colocalization, Mendelian randomization and figure generation) is available from the corresponding author on request.

## Author contributions

C.-Y.S. is the sole author and is responsible for all aspects of this work.

## Supplementary material

**Supplementary Table S1**. GWAS summary statistics analysed (study, source and accession, sample size, build).

**Supplementary Table S2**. Cross-trait LD-score regression estimates (h^2^, genetic covariance, *r*_g_, cross-trait intercept).

**Supplementary Table S3**. Colocalization at shared-signal loci by SharePro, with between-trait lead-variant LD as a descriptor and a SharePro-based status.

**Supplementary Table S4**. Two-sample Mendelian randomization estimates (all estimators and sensitivity analyses).

**Supplementary Table S5**. Female-specific fertility (Barban 2016 NEB, women and men) and cross-cohort comparisons.

**Supplementary Table S6**. Audit of the childlessness effect-orientation: per-variant effect directions at the 29 genome-wide significant NEB lead variants (> 1 Mb apart), with the genome-wide NEB correlation before and after re-orientation and the Neale children-fathered GWAS as confirmation.

**Supplementary Figure S1**. Childlessness effect-orientation audit: NEB versus childlessness effect sizes at the 29 genome-wide significant NEB lead variants, as released and after re-orientation.

