## Supplementary Information for "Locus-specific genetic overlap between male-pattern baldness, same-sex sexual behaviour and reproductive-fitness traits"

Supplementary material for "Locus-specific genetic overlap between male-pattern baldness, same-sex sexual behaviour and reproductive-fitness traits." Reference numbers match the main-text reference list.


Chen-Yang Su


#### Supplementary Methods

##### Overview and study design

We tested for shared inherited biology between male-pattern baldness (MPB), same-sex sexual behaviour (SSB) and reproductive-fitness traits using publicly available genome-wide association study (GWAS) summary statistics from individuals of European genetic ancestry. The analysis comprised three layers of increasing resolution: (i) genome-wide genetic correlation (cross-trait LD-score regression); (ii) locus-level colocalization (SharePro) at candidate and shared-signal loci; and (iii) bidirectional two-sample Mendelian randomization (MR), with a focused analysis of sex-specific reproductive fitness. All summary statistics were on genome build GRCh37/hg19; no liftover was required.

##### GWAS summary statistics

**Male-pattern baldness (MPB).** We used the BOLT-LMM summary statistics of Yap et al.[1] (UK Biobank, $N = 205,327$ European males; quantitative MPB score; 19.1 million variants including the X chromosome). The reported GREML SNP-heritability is 0.39 (estimated from individual-level data and including the X chromosome) with 624 near-independent loci. MPB association $P$-values quoted throughout are the BOLT-LMM mixture-model statistic (P_BOLT_LMM), the value plotted in the regional panels of Figure 3.

**Same-sex sexual behaviour (SSB).** We used the UK Biobank genome-wide summary statistics of Ganna et al.[2] ("ever had a same-sex sexual partner", binary): combined (GWAS Catalog GCST008651, $N = 408,995$), male-specific (GCST008649, $N = 188,825$) and female-specific (GCST008650, $N = 220,170$). The publicly released meta-analysis including 23andMe is limited to the top 10,000 SNPs; we therefore used the full genome-wide UK Biobank release. SSB summary statistics cover the autosomes only.

**Reproductive-fitness traits.** Number of children ever born (NEB) was taken from the meta-analysis of Mathieson et al.[3] ($N = 785,604$) and childlessness from the UK Biobank analysis in the same study ($N = 450,082$; logistic model, effects in log odds); both are sex-combined and cover the autosomes and X chromosome. Sex-specific reproductive success was assessed with the Neale Lab UK Biobank round-2 GWAS of number of children fathered (field 2405; males, $N = 165,492$) and number of live births (field 2734; females, $N = 193,953$); number of older siblings (field 5057; $N = 103,453$) indexed sibship size / parental fertility. According to the Neale Lab phenotype manifest, these three fields were converted to three-category scores (0, 1, 2) before analysis: children fathered 0, 1 or ≥2; live births 0–1, 2 or ≥3; older siblings 0, 1 or ≥2. Their effects are therefore changes in category score, not in the number of children.

Sources, accession numbers, sample sizes and effect-allele conventions are given in Supplementary Table S1.

#### Quality control and harmonization

For each trait we retained autosomal biallelic variants with a valid rsID, finite effect size and standard error, and (where available) imputation INFO ≥ 0.9; the effect allele and its frequency were defined per the originating tool's convention (BOLT ALLELE1/A1; METAL Allele1; Neale alternate allele). Variants were deduplicated by rsID (lowest $P$). The childlessness summary statistics, used as released, produced a strongly positive genetic correlation with number of children ever born (NEB; $r_g = +0.90$, SE 0.01). Because the source repository documents childlessness as coded 1 = childless and 0 = has children, this is the wrong sign: alleles that raise the number of children should *lower*, not raise, childlessness, so a positive NEB–childlessness correlation is incompatible with the documented phenotype coding, and Mathieson et al.[3] themselves report a correlation of −0.90. We therefore re-oriented the released childlessness effect sizes (Beta × −1) so that positive values denote increased childlessness, after which the NEB–childlessness correlation became −0.90, as expected for that coding. Childlessness and NEB share the Mathieson effect-allele convention (effect allele = Allele1, frequency = freq(Allele1)). The re-orientation was corroborated at the variant level and in an independent dataset: the released childlessness effect was sign-inconsistent with NEB at all 29 genome-wide significant NEB lead variants (greedy pruning at > 1 Mb), and the independently processed Neale "number of children fathered" GWAS (men; alternate-allele convention, not shared with Mathieson) was sign-concordant with NEB at all 26 of those variants present in that GWAS, correlated negatively with re-oriented childlessness genome-wide ($r_g = -0.90$), and gave the same MPB direction (MPB-increasing liability predicts both fewer children fathered and greater childlessness). The per-locus before-and-after directions and the genome-wide correlation in both orientations are reported in Supplementary Table S6 and Supplementary Figure S1. All childlessness results reflect this orientation. Because the MPB summary statistics report allele frequency as minor-allele frequency rather than effect-allele frequency, palindromic (A/T, C/G) variants were removed in all MR analyses involving MPB; colocalization aligned each trait's effect estimates to the 1000 Genomes EUR reference allele by allele identity. As an internal positive control we confirmed that at the reported male-specific SSB locus rs28371400 (near *TCF12*) the same allele (T) was associated with higher MPB and higher male SSB, reproducing the relationship reported by Ganna et al.[2]

#### Genome-wide genetic correlation (Aim 1)

SNP-heritability and pairwise genetic correlation ($r_g$) were estimated by cross-trait LD-score regression[6,7] implemented in GenomicSEM[8], using pre-computed European HapMap3 LD scores (eur_w_ld_chr) and the non-MHC HapMap3 SNP list. All nine traits were analysed jointly; the cross-trait LD-score intercept helps account for sample overlap arising from the shared UK Biobank participants, so $r_g$ is not expected to be biased by overlap even though several GWAS share samples. We report, for each trait pair: SNP-heritability (observed scale); genetic covariance (cov_g); $r_g$ with its standard error (delta method from the genetic-covariance matrix $\mathbf{S}$ and its sampling-covariance matrix $\mathbf{V}$) and a two-sided $P$-value; $r_g^2$ as a descriptive measure of shared additive architecture; and the asymmetric shared fractions $\text{cov\_g}/h^2_1$ and $\text{cov\_g}/h^2_2$, which quantify the proportion of each trait's additive genetic variance that is linearly shared with the other. The cross-trait genetic-covariance intercept is reported as a sample-overlap diagnostic. Genetic correlations were considered significant at a Bonferroni threshold accounting for the number of MPB-centric tests.

#### Locus-level colocalization (Aim 2)

Colocalization was assessed with SharePro[9], which integrates LD modelling with an effect-group (credible-set) representation to allow for multiple causal signals. Candidate loci were defined two ways: (i) the hypothesis-driven *TCF12*/rs28371400 locus (chr15:57,188,761) tested against male, combined and female SSB; and (ii) a systematic scan in which genome-wide significant lead variants ($P < 5 \times 10^{-8}$, clumped in plink at $r^2 < 0.001$ within 10 Mb on the 1000 Genomes EUR reference) of each partner trait were retained as shared-signal loci if MPB reached $P < 10^{-5}$ within 250 kb. For each locus we extracted a ±500 kb window from both traits, retained common rsIDs whose alleles matched the 1000 Genomes EUR reference[10] ($N = 503$), aligned both traits' effect estimates to the reference A1 allele, computed the LD correlation matrix with plink (--r --matrix), and ran SharePro with up to $K = 10$ causal signals and its default shared-signal prior ($1 \times 10^{-5}$). Reference-monomorphic variants were removed; binary partner traits (SSB, childlessness) were analysed on the scale released by the source GWAS (linear-model coefficients on the 0/1 scale for SSB, log odds for childlessness). For each effect group SharePro returns a colocalization probability (share, analogous to a posterior probability of a shared causal signal); a locus–trait pair was deemed colocalized when the maximum share ≥ 0.8. As a descriptor of signal proximity we also computed the $r^2$ between the two traits' lead variants in the 1000 Genomes EUR reference, and treated colocalized pairs with low between-trait lead-variant LD ($r^2 < 0.6$) as more tentative. Because SharePro was applied with an external 1000 Genomes LD reference rather than in-sample LD, colocalization at loci where MPB carries multiple signals (notably *TCF12* and the 17q21.31 inversion) supports a shared signal but cannot by itself resolve a single shared causal variant. The androgen-receptor X-chromosome locus (*AR*/*EDA2R*, chrX:66.4 Mb) was examined by regional lookup because SSB lacks X-chromosome coverage and a dedicated 1000 Genomes EUR chrX reference was built from the Phase 3 release.

#### Mendelian randomization (Aim 3) and reproductive-fitness analysis (Aim 4)

Two-sample MR was performed with the TwoSampleMR package[11]. Genetic instruments were genome-wide significant ($P < 5 \times 10^{-8}$), LD-independent (plink clumping, $r^2 < 0.001$, 10 Mb, 1000 Genomes EUR) variants from the exposure GWAS. Exposure and outcome were harmonized with palindromic variants removed (action = 3). The primary estimator was inverse-variance weighted (IVW) MR, with MR-Egger, weighted-median, weighted-mode and simple-mode estimators as sensitivity analyses; between-instrument heterogeneity (Cochran's $Q$) and directional pleiotropy (MR-Egger intercept) were assessed, and instrument strength summarized by the mean $F$-statistic. We tested both causal directions (MPB as the exposure with SSB as the outcome, and the reverse) and, for the fitness analysis, MPB as the exposure with NEB, childlessness, children fathered (men), live births (women) and number of older siblings as outcomes. To test a sexually antagonistic (female-benefit) hypothesis in a larger female sample and to assess robustness to UK Biobank–specific confounding, we additionally analysed MPB against the sex-specific number-of-children-ever-born GWAS of Barban et al.[4] (women $N = 225,230$; men $N = 103,909$; GWAS Catalog GCST006047/GCST006046; $Z$-scores converted to standardized effect sizes), which derive predominantly from cohorts independent of the UK Biobank. Because MPB, SSB and the UK Biobank fitness GWAS share UK Biobank participants wherever the outcome GWAS includes men, two-sample MR estimates are biased toward the confounded observational association; MR results are therefore interpreted as directional sensitivity analyses supporting the colocalization and genetic-correlation findings rather than as assumption-free causal estimates.

##### Software

GenomicSEM (munge/ldsc), TwoSampleMR, SharePro, plink v1.9[12], tabix/htslib, and R 4.5.2 (data.table, ggplot2, patchwork). Analysis code is available from the corresponding author on request.

#### Supplementary Tables

The supplementary tables are provided in the workbook Supplementary_Tables.xlsx (sheets ST1–ST6).

**Supplementary Table S1.** GWAS summary statistics analysed (study, source and accession, sample size, genome build).

**Supplementary Table S2.** Cross-trait LD-score regression estimates (SNP-heritability, genetic covariance, $r_g$, cross-trait intercept).

**Supplementary Table S3.** Colocalization at shared-signal loci by SharePro, with between-trait lead-variant LD as a descriptor and a SharePro-based status.

**Supplementary Table S4.** Two-sample Mendelian randomization estimates (all estimators and sensitivity analyses).

**Supplementary Table S5.** Female-specific fertility (Barban 2016 number of children ever born, women and men) and cross-cohort comparisons.

**Supplementary Table S6.** Audit of the childlessness effect-orientation. Per-variant effect directions at the 29 genome-wide significant NEB lead variants (> 1 Mb apart) for childlessness as released and after re-orientation (Beta × −1), with the independently processed Neale children-fathered GWAS as confirmation; all effects aligned to the NEB-increasing allele.

### Supplementary Figures

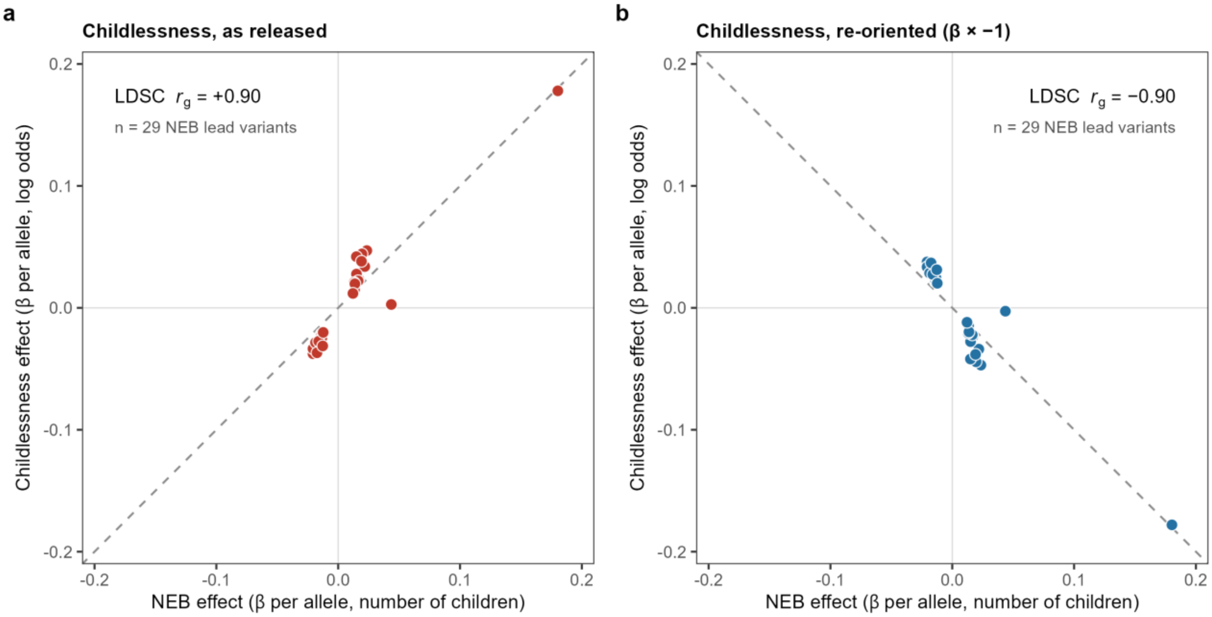


**Supplementary Figure S1. Audit of the childlessness effect-orientation.** Per-allele effect sizes at the 29 genome-wide significant lead variants (> 1 Mb apart) for number of children ever born (NEB), comparing NEB (x-axis; number of children) with childlessness (y-axis; log odds) (**a**) as released by Mathieson et al.[3] and (**b**) after re-orientation (Beta × −1). Effects are aligned to the Mathieson Allele1; the dashed line is $y = x$ in (a) and $y = -x$ in (b), drawn as a guide to direction only because the two axes are on different scales. The annotated value is the genome-wide cross-trait LD-score-regression genetic correlation ($r_g$) between NEB and childlessness in each orientation. As released, the childlessness effect tracks NEB ($r_g = +0.90$), inconsistent with the source coding of 1 = childless; after re-orientation it opposes NEB ($r_g = -0.90$), as expected. Per-locus values, including the independently processed Neale children-fathered GWAS, are in Supplementary Table S6.
